# Retrieval-Augmented Large Language Models for Automated Classification of Clinical Narratives

**DOI:** 10.64898/2026.11.30.26369304

**Authors:** Jiancheng Ye, Mudasser Rasool

## Abstract

**Background:** Clinical narratives recorded in the National Electronic Injury Surveillance System (NEISS) are manually coded to assign diagnosis, body part, and product classifications. Although large language models (LLMs) may offer opportunities to automate this process, it remains unclear whether providing official coding guidance improves classification performance.

**Methods:** We analyzed the complete 2025 NEISS public-use file, comprising 410,201 eligible records. Using 179 paired development cases, we evaluated GPT-6 Luna under three configurations: (1) the code dictionary alone, (2) the code dictionary supplemented with five passages retrieved from the 2025 coding manual using retrieval-augmented generation (RAG), and (3) RAG supplemented with output verification. A separate 25-case pilot included rule-based and conventional text-classification baselines. Model failures and abstentions were classified as errors. For the primary product endpoint, a prediction was considered correct if it matched any recorded product. The primary contrast was the difference between RAG and the LLM-only configuration.

**Results:** End-to-end accuracy for diagnosis, body part, and any recorded product was 0.542, 0.564, and 0.464, respectively, for the LLM-only configuration; 0.609, 0.536, and 0.402 for RAG; and 0.642, 0.592, and 0.469 for verified RAG. Compared with the LLM-only configuration, RAG yielded macro-F1 differences of +0.057 (95% bootstrap interval, −0.038 to 0.146) for diagnosis, −0.030 (−0.084 to 0.036) for body part, and −0.062 (−0.084 to 0.001) for the first recorded product (Product_1); none of these differences was statistically significant after Holm adjustment (adjusted P ≥ 0.385). Abstentions, which occurred in 27%–34% of cases, accounted for the majority of errors across systems and classification tasks. Abstention rates were particularly high among patients aged ≥65 years, affecting 53%–64% of cases in this age group. Furthermore, vector-based retrieval returned the expected coding passage for only 3 of 8 product-related queries.

**Conclusions:** Incorporating retrieved official coding guidance into an LLM-based approach did not consistently improve the classification of NEISS injury narratives. Nevertheless, verified RAG demonstrated modest improvements in overall accuracy across classification tasks. These findings highlight opportunities to further refine LLM-based coding approaches, particularly with respect to reducing abstentions and improving retrieval of product-specific coding guidance.

## INTRODUCTION

The National Electronic Injury Surveillance System (NEISS), operated by the US Consumer Product Safety Commission (CPSC), is the principal national source of data on consumer product–related injuries treated in hospital emergency departments (EDs).[1] At each participating hospital, trained coders review the ED record, write a brief narrative and assign structured codes for diagnosis, affected body part and up to three involved products according to the annual NEISS Coding Manual.[2] Because hospitals are selected as a stratified probability sample, case weights yield national estimates that inform hazard identification, recalls and safety standards. Abstraction and coding remain labor-intensive, and the CPSC has announced a modernization of the system intended to reduce manual handling of medical records and to detect rare and emerging hazards sooner.[3]

Automated classification of clinical narratives has a long history.[4] Bayesian, fuzzy and other supervised machine-learning methods have assigned cause and event codes to occupational and ED injury narratives with high accuracy for frequent categories,[5, 6] and deep-learning classifiers have been used to extract injury circumstances from NEISS narratives.[7] These approaches require large labeled training sets, perform less well on infrequent categories and must be retrained when coding rules change.[8] Large language models (LLMs) can follow coding instructions without task-specific training, but they frequently generate plausible yet incorrect codes when asked to reproduce standardized terminologies,[9] and their agreement with established methods for extracting information from NEISS narratives has been variable.[10, 11] Retrieval-augmented generation (RAG), which supplies passages from an external corpus at inference time,[12] may ground predictions in authoritative rules. Retrieval and tool use have improved LLM performance on medical code assignment,[13, 14] although gains in medical question answering vary across models, corpora and retrievers.[15, 16]

Four features of NEISS coding complicate the evaluation of such systems. First, the product taxonomy is large and highly imbalanced, so overall accuracy can conceal poor performance on the infrequent products that matter for detecting emerging hazards.[17] Second, a case may involve several products whose recorded order is generally not meaningful,[18] so scoring only the first recorded product can penalize correct predictions. Third, generative systems may abstain, fail to return a complete output, or return codes that are valid in the dictionary but unsupported by the narrative; structural validity therefore cannot be equated with correctness.[19] Fourth, coders assign codes from the complete ED record, whereas the public narrative is an abbreviated summary, so agreement with a recorded code measures agreement with an administrative reference label rather than definitive clinical correctness.[20] Reporting guidance for LLM studies accordingly emphasizes explicit definitions of outputs, failure handling and evaluation samples.[21]

In this study, we report a development-stage evaluation of an LLM coding pipeline for the 2025 NEISS. The primary question was whether retrieval of passages from the official coding manual improves diagnosis, body-part and product coding relative to the same LLM supplied with the code dictionary alone. We evaluated five systems—keyword rules, a term frequency–inverse document frequency (TF-IDF) classifier, the LLM alone, the LLM with retrieval, and the LLM with retrieval and output verification—in two disjoint development samples. Failures and abstentions were scored as errors, the primary product endpoint was order-invariant, and completion, class-level performance, output validity and retrieval quality were examined separately.

## RESULTS

### Study cohort and evaluation samples

All 410,201 records in the 2025 NEISS public file met the eligibility criteria, and none were excluded. Case identifiers were unique and no narrative was missing. The records represented an estimated 16,485,413 ED visits. After weighting, 27.6% of visits involved patients younger than 18 years, 43.0% patients aged 18–64 years and 29.3% patients aged 65 years or older, and 53.0% involved male patients (Table 1). Additional unweighted characteristics are presented in Supplementary Table 1.

**Table 1.** Age and sex of the 2025 NEISS eligible cohort.

| **Characteristic** | **Category** | **Records, n** | **Weighted %** |
|---|---|---|---|
| Age group, years | <18 | 162,894 | 27.630 |
|  | 18–64 | 148,988 | 43.014 |
|  | ≥65 | 98,274 | 29.345 |
|  | Unknown | 45 | 0.011 |
| Sex | Male | 221,547 | 52.951 |
|  | Female | 188,542 | 47.017 |
|  | Unknown | 112 | 0.032 |
| All eligible records |  | 410,201 | 100.000 |

Note: Records are observed counts. Weighted percentages are national point estimates computed with NEISS case weights (sum of weights, 16,485,412.9 estimated ED visits); design-based confidence intervals were not computed. Age was coded as unknown in 45 records and sex in 112.

Records were allocated to development (246,121), validation (82,040) and locked-test (82,040) partitions and, separately, to primary sampling unit (PSU)-grouped partitions of 257,295, 80,439 and 72,467 records drawn from 46, 16 and 15 PSUs, respectively (Fig. 1a). An audit of normalized narratives identified 797 groups of exact duplicates, none of which spanned the development and locked-test partitions. The LLM-based systems were evaluated in two disjoint samples of development cases: a 25-case pilot coded by all five systems (125 predictions) and a 179-case paired sample coded by the three LLM-based systems (537 predictions) (Fig. 1a). The LLM-based systems were scored on development cases only, and no locked-test reference outcomes were used.

**Fig. 1.**
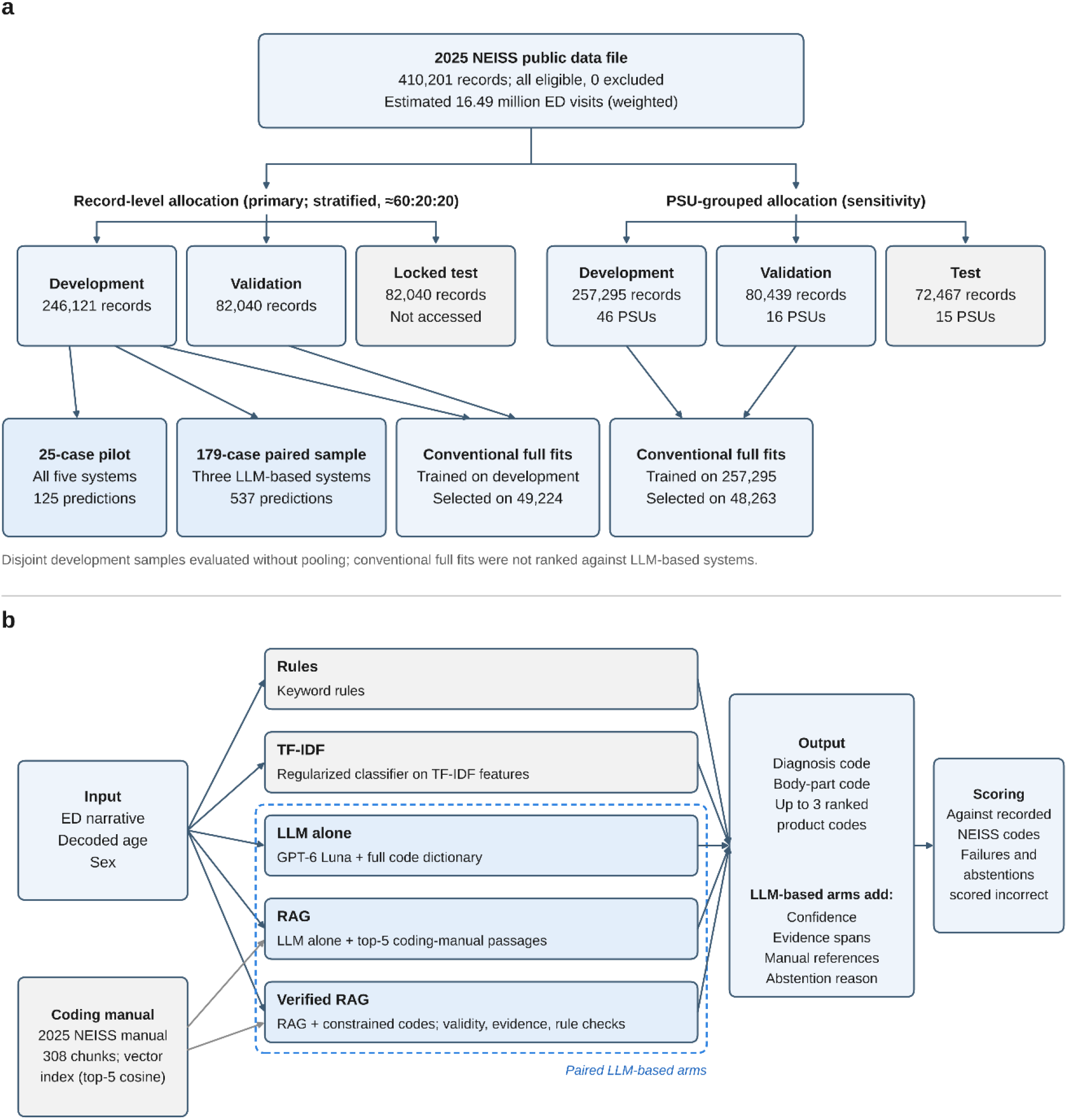
Study design and coding systems. **a**, Eligible 2025 NEISS records, the record-level and PSU-grouped partitions, and the samples used for evaluation. The LLM-based systems were evaluated in two disjoint development samples; conventional baselines were additionally fitted on the full development partition and evaluated on a model-selection subset of the validation partition. Locked-test outcomes were not accessed. **b**, Inputs, coding systems and outputs. The LLM-alone and RAG arms received the same code dictionary, so their contrast isolates the contribution of retrieved manual passages. PSU, primary sampling unit; TF-IDF, term frequency–inverse document frequency.

### Coding accuracy

In the 179-case paired sample, end-to-end accuracy with the LLM alone was 0.542 (95% CI 0.469–0.613) for diagnosis, 0.564 (0.491–0.635) for body part and 0.464 (0.392–0.537) for any recorded product (Table 2). With RAG, diagnosis accuracy was higher (0.609; 0.536–0.677), whereas body-part (0.536; 0.463–0.608) and product (0.402; 0.333–0.475) accuracy were lower. Verified RAG had the highest observed accuracy for diagnosis (0.642; 0.570–0.709), body part (0.592; 0.519–0.661) and product (0.469; 0.398–0.542), and for joint coding of diagnosis, body part and Product_1 (0.385; 0.317–0.458, versus 0.318 for the LLM alone and 0.335 for RAG). Order-invariant scoring raised product accuracy above Product_1 accuracy by 2.8, 1.7 and 1.1 percentage points for the three systems. Ranked alternatives added little: Allowing three predictions added one correct case each for RAG and verified RAG. The LLM-alone count was unchanged (Supplementary Table 5).

**Table 2.** End-to-end coding accuracy by evaluation sample and system.

| **Sample** | **System** | **Diagnosis** | **Body part** | **Product, any recorded** | **Product_1** | **Joint** |
|---|---|---|---|---|---|---|
| Paired development (n = 179) | LLM alone | 0.542 (0.469–0.613) | 0.564 (0.491–0.635) | 0.464 (0.392–0.537) | 0.436 (0.365–0.509) | 0.318 (0.255–0.390) |
|  | RAG | 0.609 (0.536–0.677) | 0.536 (0.463–0.608) | 0.402 (0.333–0.475) | 0.385 (0.317–0.458) | 0.335 (0.270–0.407) |
|  | Verified RAG | 0.642 (0.570–0.709) | 0.592 (0.519–0.661) | 0.469 (0.398–0.542) | 0.458 (0.387–0.531) | 0.385 (0.317–0.458) |
| Pilot (n = 25) | Rules | 0.840 (0.653–0.936) | 0.560 (0.371–0.733) | 0.320 (0.172–0.516) | 0.320 (0.172–0.516) | 0.120 (0.042–0.300) |
|  | TF-IDF | 0.960 (0.805–0.993) | 0.880 (0.700–0.958) | 0.680 (0.484–0.828) | 0.680 (0.484–0.828) | 0.560 (0.371–0.733) |
|  | LLM alone | 0.680 (0.484–0.828) | 0.760 (0.566–0.885) | 0.520 (0.335–0.700) | 0.520 (0.335–0.700) | 0.480 (0.300–0.665) |
|  | RAG | 0.640 (0.445–0.798) | 0.640 (0.445–0.798) | 0.520 (0.335–0.700) | 0.520 (0.335–0.700) | 0.480 (0.300–0.665) |
|  | Verified RAG | 0.720 (0.524–0.857) | 0.720 (0.524–0.857) | 0.560 (0.371–0.733) | 0.560 (0.371–0.733) | 0.560 (0.371–0.733) |

Note: Values are proportions with Wilson 95% confidence intervals. Generation failures, invalid first codes and record-level abstentions are scored as incorrect and retained in denominators. Product, any recorded: the first predicted product matches any valid recorded product (primary product endpoint). Product\_1: the first predicted product matches the first recorded product. Joint: diagnosis, body part and Product\_1 all correct. The pilot rules and TF-IDF baselines were trained on 5,000 development records.

In the 25-case pilot, the TF-IDF classifier trained on 5,000 development records had the highest observed accuracy for diagnosis (0.960), body part (0.880) and product (0.680), the rules baseline had the lowest product accuracy (0.320), and the three LLM-based systems had product accuracies of 0.520–0.560. Pilot intervals were wide (Table 2).

### Effect of retrieval

The contrast compared RAG with the same LLM without retrieval in the paired sample (Fig. 2). RAG-minus-LLM differences in macro-F1 were +0.057 (95% bootstrap interval −0.038 to 0.146) for diagnosis, −0.030 (−0.084 to 0.036) for body part and −0.062 (−0.084 to 0.001) for Product_1, with Holm-adjusted permutation P values of 0.422, 0.422 and 0.385. Differences in accuracy were +6.7 percentage points (−0.6 to 14.0) for diagnosis, −2.8 (−9.5 to 3.4) for body part and −5.0 (−11.2 to 0.6) for Product_1, with Holm-adjusted McNemar P values of 0.311, 0.487 and 0.311. For the order-invariant product endpoint, the observed difference was −6.1 percentage points (72 versus 83 correct cases); paired inference was not performed for this endpoint. The direction of the retrieval effect therefore differed by task; with 179 cases, these results also do not establish equivalence. The verified RAG exceeded the LLM alone by 10.1, 2.8 and 0.6 percentage points for diagnosis, body part and any recorded product.

**Fig. 2.**
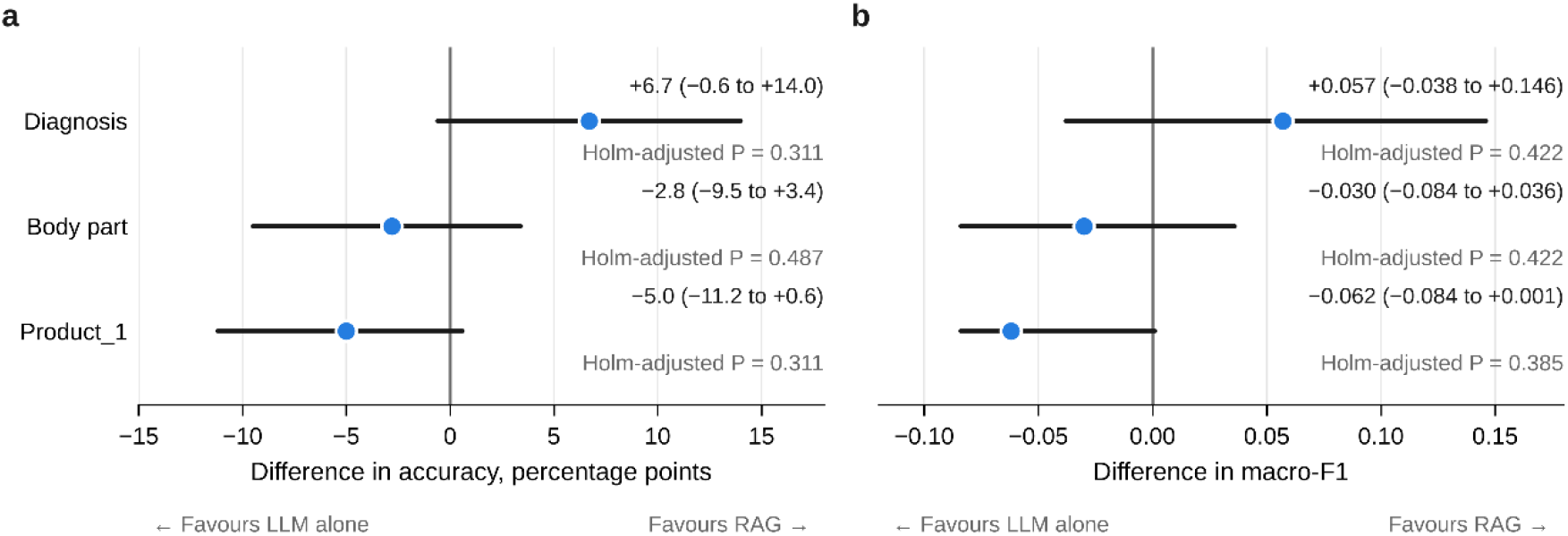
Paired effect of retrieval in the 179-case development sample. **a**, Differences in end-to-end accuracy (RAG minus LLM alone, percentage points). **b**, Differences in observed-reference macro-F1. Points show paired estimates and horizontal lines show 95% percentile intervals from 2,000 paired bootstrap resamples with fixed label sets. P values are Holm-adjusted within each three-task family (exact McNemar’s tests for accuracy; 2,000 paired label-swap permutations for macro-F1). Product comparisons use Product_1. Macro-F1 difference intervals can be displaced toward zero when rare classes are absent from resamples (Supplementary Methods 2).

### Completion and accuracy among completed predictions

Explicit record-level abstentions occurred in 56 (31.3%; 95% CI 24.9–38.4), 61 (34.1%; 27.5–41.3) and 49 (27.4%; 21.4–34.3) of 179 cases for the LLM alone, RAG and verified RAG, respectively, and 5, 3 and 4 outputs were unsuccessful; abstentions and unsuccessful outputs did not overlap (Table 3). Diagnosis and body-part completion was therefore 0.659, 0.642 and 0.704, and product completion, which additionally required a valid first product code, was 0.631, 0.603 and 0.698 (Supplementary Table 2). Uncompleted predictions accounted for 57–91% of incorrect end-to-end outcomes across systems and tasks (Fig. 3).

**Fig. 3.**
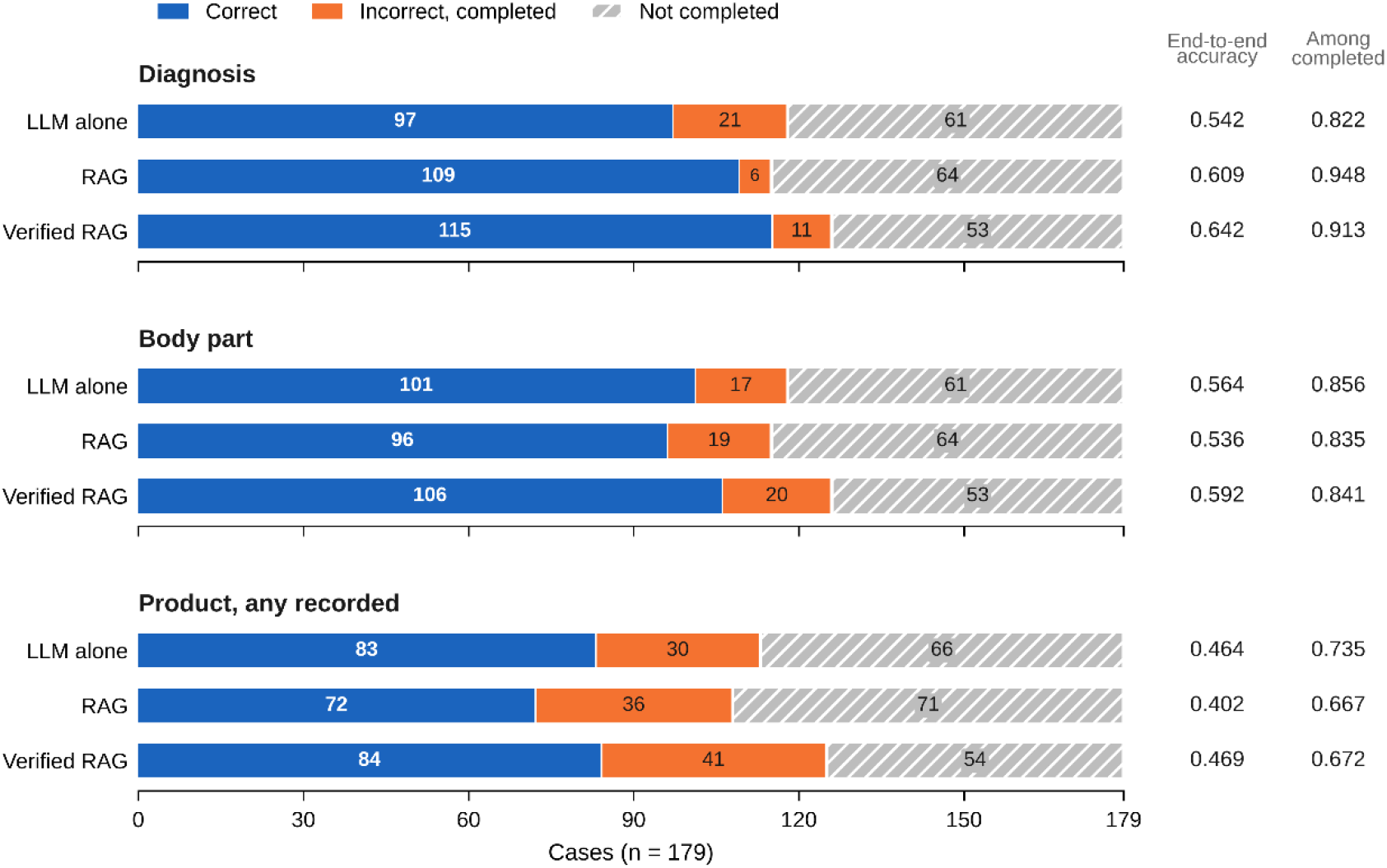
Decomposition of end-to-end outcomes in the 179-case development sample. For each task and system, cases are divided into correct predictions, incorrect completed predictions and uncompleted predictions (record-level abstentions, unsuccessful outputs and, for products, missing or invalid first product codes). Labels give end-to-end accuracy and accuracy among completed predictions. Product correctness uses the order-invariant any-recorded-product endpoint.

**Table 3.** Output completion and structural validity in the 179-case development sample.

| **Measure** | **LLM alone** | **RAG** | **Verified RAG** |
|---|---|---|---|
| Record-level abstentions, n (%) | 56 (31.3) | 61 (34.1) | 49 (27.4) |
| Unsuccessful outputs, n | 5 | 3 | 4 |
| Schema-valid outputs, n | 174 | 176 | 175 |
| Outputs with all supplied codes valid, n | 131 | 123 | 141 |
| Invalid product codes, n | 1 | 0 | 0 |
| Cross-field rule violations, n | 0 | 0 | 0 |
| Outputs meeting special-case review conditions, n | 3 | 3 | 5 |
| Outputs supplying diagnosis code 74, n | 3 | 3 | 4 |

Note: Each system produced 179 outputs. Unsuccessful outputs comprise 9 responses (across the three systems) truncated at the 766-token output limit and 3 outputs that failed for other recorded reasons; none overlapped with abstentions. Counts of outputs with all supplied codes valid can include abstained records that supplied codes and are not completion counts. Schema and code validity establish structural consistency, not semantic correctness.

Among completed predictions, diagnosis accuracy was 0.822 (0.743–0.881) for the LLM alone, 0.948 (0.891–0.976) for RAG and 0.913 (0.850–0.951) for verified RAG; body-part accuracy was 0.856 (0.781–0.908), 0.835 (0.756–0.892) and 0.841 (0.768–0.895); and any-product accuracy was 0.735 (0.646–0.807), 0.667 (0.573–0.748) and 0.672 (0.586–0.748). Verified RAG completed 125 product predictions and matched a recorded product in 84. The LLM alone completed 113 and matched 83. Accuracy among completed predictions was 67.2% and 73.5%, respectively.

### Class-level performance

The 179 reference Product_1 codes comprised 84 of the 806 product classes. Observed-reference macro-F1 for Product_1 was 0.518 for the LLM alone, 0.456 for RAG and 0.509 for verified RAG; for diagnosis it was 0.615, 0.672 and 0.728, and for body part 0.619, 0.590 and 0.688 (Supplementary Table 2). Verified RAG had higher Product_1 accuracy than the LLM alone (0.458 versus 0.436) but lower Product_1 macro-F1 (0.509 versus 0.518), so the gain in overall accuracy did not extend across product classes. Valid Product_1 predictions outside the observed reference label set numbered 23, 24 and 28 (Supplementary Table 4). Full-taxonomy macro-F1 was 0.054, 0.048 and 0.053; because the 722 classes absent from the sample contribute zero, these values equal the observed-reference values scaled by 84/806 and carry no information about unobserved classes. All 179 reference Product_1 codes mapped to a unique broad product group, and product-group accuracy was 0.553, 0.536 and 0.603 (Supplementary Table 3).

### Age-group diagnostics

The paired sample included 69 patients younger than 18 years, 65 aged 18–64 years and 45 aged 65 years or older. End-to-end accuracy was lowest in the oldest group for every system and task (Fig. 4). For verified RAG, diagnosis accuracy was 0.378 (0.251–0.524) in patients aged ≥65 years versus 0.738 (0.620–0.830) in those aged 18–64 years, and Product_1 accuracy was 0.200 (0.109–0.338) versus 0.569 (0.448–0.682). Record-level abstention occurred in 64.4%, 62.2% and 53.3% of patients aged ≥65 years with the three systems, compared with 13.0–20.3% of children and 16.9–32.3% of adults aged 18–64 years (Supplementary Table 6). Among completed predictions, diagnosis accuracy in the oldest group was 0.714 (n = 14), 0.882 (n = 17) and 0.895 (n = 19), closer to that of the other age groups, whereas body-part and Product_1 accuracy remained lower (0.684 and 0.500 for verified RAG; Supplementary Table 8). The oldest group had the highest mean narrative length (144.9 characters).

**Fig. 4.**
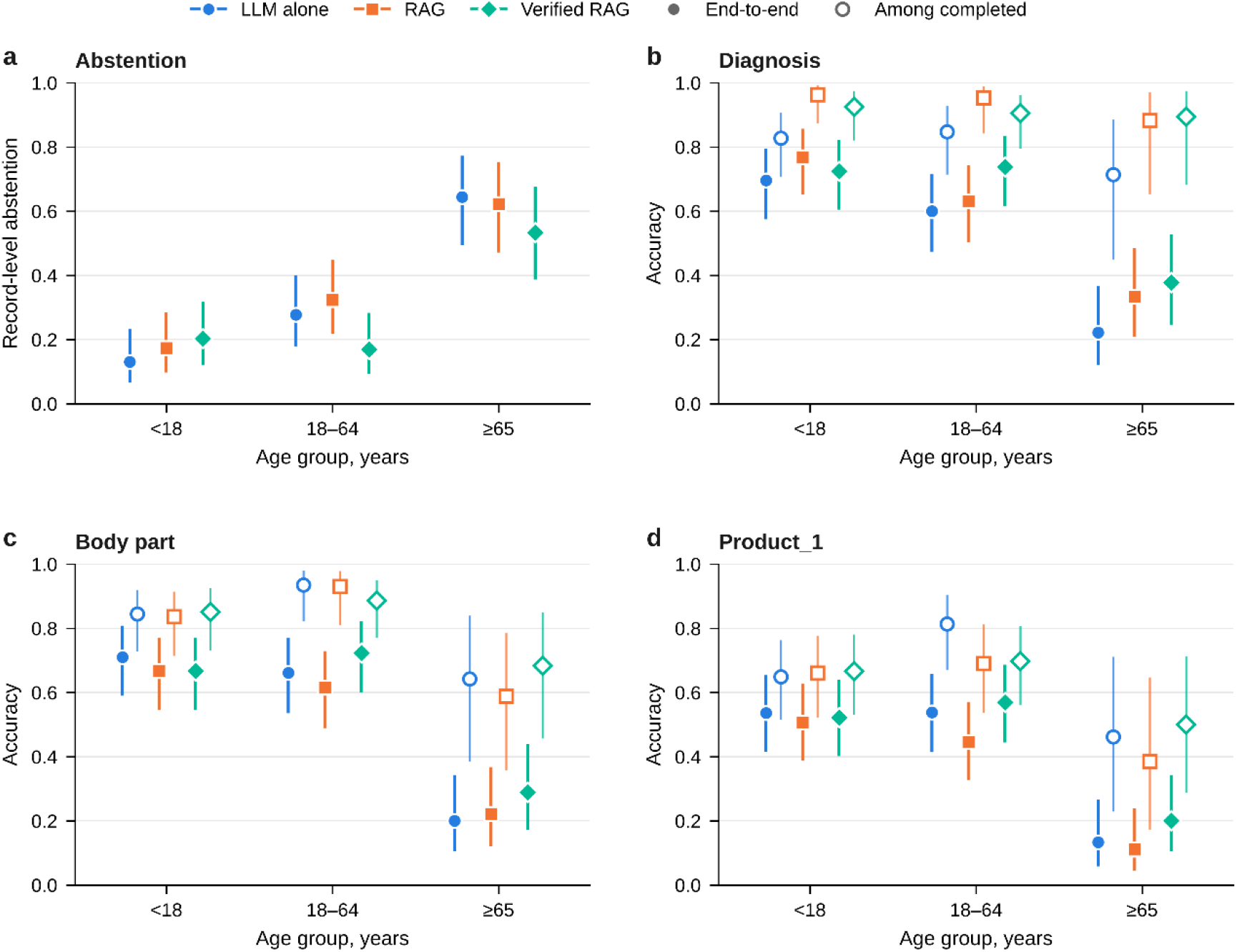
Coding performance by age group in the 179-case development sample. **a**, Proportion of cases with a record-level abstention. **b–d**, End-to-end accuracy (filled markers) and accuracy among completed predictions (open markers) for diagnosis (**b**), body part (**c**) and Product_1 (**d**). Vertical lines are Wilson 95% confidence intervals. Group sizes: <18 years, n = 69; 18–64 years, n = 65; ≥65 years, n = 45.

### Output validity and rule checks

Of 179 outputs per system, 174, 176 and 175 were schema-valid (Table 3). The only invalid product code was 0402, returned once by the LLM alone. No violations of the implemented cross-field rules were detected, and 3, 3 and 5 outputs met special-case review conditions. Diagnosis code 74, whose definition differs between sections of the 2025 manual (Supplementary Note 1), was supplied in ten outputs across four records supplied code 74. Six of the ten outputs also contained an abstention; these outputs were flagged for review and were not treated as confirmed errors.

### Retrieval of coding-manual evidence

With the evaluated configuration, vector retrieval returned the expected manual passage among the top five results for 19 of 24 source-checked fixtures (0.792; 95% CI 0.595–0.908), including all diagnosis (6/6), anatomy (4/4) and special-rule (6/6) fixtures but only 3 of 8 product fixtures (Table 4). The five misses concerned acetaminophen, sander, miter, rugby and aerosol entries. Index rankings agreed with exact cosine search for all 24 queries, so the misses were not attributable to approximate nearest-neighbor search. In offline analyses without new embedding requests, lexical search over an entry-level index of 2,845 manual entries covering all 806 product codes retrieved the expected entry for 7 of 8 product fixtures, and lexical search over the original chunks and rank fusion of vector and lexical rankings retrieved the expected passage for 21 and 20 of 24 fixtures. Lexical search retrieved the expected source for narrative queries and for 99 of 100 literal entry-title controls.

**Table 4.** Retrieval of expected coding-manual evidence.

| **Query set** | **Retrieval method** | **Hits/queries** | **Proportion (95% CI)** |
|---|---|---|---|
| Source-checked fixtures, all | Vector search over semantic chunks (evaluated configuration) | 19/24 | 0.792 (0.595–0.908) |
| Source-checked fixtures, product | Vector search over semantic chunks (evaluated configuration) | 3/8 | 0.375 (0.137–0.694) |
| Source-checked fixtures, product | Lexical search over manual entries | 7/8 | 0.875 (0.529–0.978) |
| Source-checked fixtures, all | Lexical search over semantic chunks | 21/24 | 0.875 (0.690–0.957) |
| Source-checked fixtures, all | Rank fusion of vector and lexical rankings | 20/24 | 0.833 (0.641–0.933) |
| Narrative queries | Lexical search | 34/40 | 0.850 (0.709–0.929) |
| Literal entry-title controls | Lexical search | 99/100 | 0.990 (0.946–0.998) |

Note: Source-checked fixtures comprised 6 diagnosis, 4 anatomy, 8 product and 6 special-rule queries, each with a pre-identified expected passage. In the evaluated configuration (308 chunks; text-embedding-3-small embeddings; Pinecone index), a hit required the expected passage among the top five results. The entry-level index contained 2,845 entries covering 806 product codes. Offline analyses used saved vectors without new embedding or index requests and were not used for coding. Intervals are Wilson 95% confidence intervals.

### Conventional baselines fitted on the full development partition

Trained on 246,121 development records and evaluated on 49,224 model-selection records, the TF-IDF classifier achieved accuracies of 0.940 (0.938–0.942) for diagnosis, 0.915 (0.913–0.918) for body part and 0.845 (0.842–0.848) for Product_1, with macro-F1 of 0.815, 0.870 and 0.317, respectively; the rules baseline achieved 0.706, 0.605 and 0.332 (Supplementary Table 9). Results in the PSU-grouped allocation were similar (TF-IDF accuracy 0.924, 0.880 and 0.835). High product accuracy combined with low product macro-F1 indicates that TF-IDF performance was concentrated in frequent product classes.

### Output-length reliability check

When the 25 pilot cases were re-run with the output limit raised from 766 to 1,536 tokens, 73 of 75 outputs were schema-complete (Supplementary Table 10). Complete coding predictions, with all three fields valid and no abstention, were obtained for 19, 14 and 13 of 25 cases with the LLM alone, RAG and verified RAG. Raising the output limit alone therefore did not eliminate truncation.

## DISCUSSION

In this paired development evaluation, retrieval of passages from the official 2025 NEISS Coding Manual did not consistently improve the coding performance of an LLM that had already been given the code dictionary. The estimated effect of retrieval favored diagnosis but not body-part or product coding. Adding output verification yielded the highest observed end-to-end accuracy; for products, this advantage reflected fewer abstentions rather than higher accuracy among completed predictions. Across systems, abstention rather than incorrect coding among completed predictions was the largest source of error, and it was concentrated among adults aged 65 years or older. Product coding was the most difficult task, and the evaluated retrieval configuration seldom located product entries.

Several features of the design may explain the limited effect of retrieval. Because both LLM arms received the complete dictionary, retrieval could contribute only rules, definitions and examples beyond the code labels. Such rules matter most where the manual sets priorities among competing diagnoses, which is consistent with the higher diagnosis accuracy among completed RAG predictions (0.948 versus 0.822), although this comparison is not paired and the end-to-end effect remained uncertain. For products, the relevant evidence is usually a single entry among 806 codes, whereas the evaluated index grouped entries into chunks of 300–800 tokens. Embedding a chunk that lists many products may dilute the similarity signal of any one entry, a plausible explanation for the low product fixture recall. Entry-level lexical search retrieved seven of eight product targets, compared with three of eight for chunk-level vector search. Even when relevant passages are retrieved, LLMs do not always use long contexts effectively, [22] and retrieved descriptions of special conditions might encourage abstention; RAG abstained slightly more often than the LLM alone.

The pipeline was designed to abstain when the narrative did not support a code, which is preferable to unsupported coding in surveillance. However, abstention in 27–34% of records limits any end-to-end benefit, and the high accuracy among completed diagnosis predictions (0.822–0.948) does not represent achievable performance without a validated policy that determines which cases are completed. Selective prediction requires calibrated confidence and an operating point chosen on independent data, with coverage and selective accuracy reported together.[23] These were not evaluated, and all outputs of the current pipeline would require human review. The concentration of abstention among older adults is a further concern. Patients aged 65 years or older accounted for 29.3% of weighted ED visits in this cohort, so lower completion in this group would under-represent them in any estimates derived only from automatically coded records. Narratives in this group were longer, not shorter; differences in case mix, such as the distribution of diagnoses and products, are plausible contributors and were not adjusted for. Accuracy and class-level metrics diverged in ways that matter for surveillance. The fully fitted TF-IDF classifier reached a product accuracy of 0.845 but a product macro-F1 of 0.317 and verified RAG improved Product_1 accuracy while reducing macro-F1 relative to the LLM alone. In a highly imbalanced taxonomy, accuracy is dominated by frequent classes, whereas the detection of emerging hazards often depends on infrequent products.[18] Class-level metrics therefore need an explicit label set and reported class support. In small samples, full-taxonomy macro-F1 is uninformative: with 84 of 806 product classes observed, it is a fixed rescaling of the observed-reference value. Characterizing performance on rare products will require larger evaluation samples with per-class support.

These findings are consistent with previous work. Supervised classifiers trained on large labeled corpora have achieved high accuracy for frequent injury categories,[8] as did the fully fitted TF-IDF baseline here for frequent product classes. LLMs have shown limited accuracy when generating standardized codes without external support [9] and variable agreement when extracting information from NEISS narratives, whereas augmentation with retrieval or tools has improved code assignment in other coding systems [13] and medical question answering to varying degrees.[15] In NEISS coding, where the comparison arm already received the dictionary, the additional value of retrieved manual passages was smaller and less consistent than these gains might suggest. For surveillance practice, these results do not support autonomous LLM coding of NEISS narratives. An assistant that proposes codes with traceable evidence for review by trained coders may be feasible, particularly for diagnosis, but its value depends on the proportion of records it can complete reliably, which was not established here. As the CPSC modernizes NEISS data collection, any automated coding component will require evaluation of a frozen configuration on held-out hospitals with independent human adjudication before it contributes to national estimates.

This study has several strengths. It used a complete annual NEISS cohort with record-level and PSU-grouped partitions, and the locked-test partition remained unused. The paired design isolated the contribution of retrieval by supplying the same dictionary to both LLM arms. Failures and abstentions were retained in denominators, the primary product endpoint respected the unordered nature of recorded products, class-level label sets were defined explicitly, and structural validity was reported separately from correctness. Original outputs were preserved, retrieval rankings were checked against exact search, and duplicate narratives were audited to guard against leakage between partitions.[24]

The study also has several limitations. The 179-case development sample was an interrupted prefix of an ordered case list, and the primary product endpoint and label-set policy were revised after reviewing development results. LLM-based systems were not evaluated on validation, locked-test, or PSU-grouped partitions, and the use of a single annual NEISS release limits generalizability. Additionally, reference codes were assigned using complete ED records, whereas models received only abbreviated public narratives, age, and sex; therefore, disagreement does not necessarily indicate model error. Independent, blinded human adjudication was not performed. The evaluation also relied on a single proprietary model with an undated identifier, [25] potentially changing behavior, and possible exposure to NEISS narratives during training.[26] Different cohorts were used for pilot baselines and full model evaluations, precluding direct comparisons.[27] Retrieval fixtures were limited, alternative retrieval methods were not evaluated downstream, and a code 74 discrepancy remains unresolved. Persistent truncation and abstention further indicate the need for configuration refinement.[28] Future studies should use frozen configurations, prespecified endpoints and analysis plans, identical held-out evaluation cohorts, and independent human adjudication. Confidence calibration and assessment of coverage and selective accuracy should also be incorporated into confirmatory evaluation.[29]

## CONCLUSION

Retrieval of official coding rules did not consistently improve LLM-based classification of NEISS injury narratives in this development evaluation. Abstentions, particularly among older adults, and limitations in retrieving product-specific coding guidance were the primary challenges. Further refinement to improve coding completion and product retrieval, followed by confirmatory evaluation using independent human adjudication, will help establish the accuracy and potential utility of these systems.

## METHODS

### Study design

This was a retrospective development and internal evaluation study of automated coding of publicly released NEISS records. The unit of analysis was the NEISS record, and the task was to reproduce surveillance codes from the narrative and demographic inputs, not to predict clinical outcomes. Reporting was informed by the TRIPOD-LLM [21] and RECORD [30] statements. All analyses of the LLM-based systems used development-partition cases only; reference outcomes of the validation and locked-test partitions were not accessed for these analyses. All analyses used the stored model outputs; models were queried again only in the output-length reliability check.

### Data source and eligibility

We used the complete 2025 NEISS public data file and the 2025 NEISS Coding Manual (January 2025, revision 1). NEISS collects data from a stratified probability sample of US hospitals with EDs, and each record carries a sampling weight, a stratum and a PSU identifier. Each record includes a free-text narrative, patient age and sex, and coded fields for diagnosis, body part, disposition and up to three products. The coding dictionary derived from the manual contained 30 diagnosis codes, 26 body-part codes and 806 product codes.

Records were eligible if they had a non-empty narrative, valid primary diagnosis and body-part codes, and at least one valid product code; no restriction was placed on age, mechanism, diagnosis, product or disposition. Case identifiers were checked for uniqueness, and body-part code 0 (internal) was treated as a valid code rather than as missing. NEISS ages recorded in months for children younger than 2 years (values of 200 or more) were converted to years, and unknown age was retained as a separate category. The sum of weights estimates the ED visits represented by the data, not the number of injured persons or of all injuries nationally. Design-based variance was not estimated for weighted percentages. All model performance measures were unweighted and record-level.[31]

### Data partitions and evaluation samples

Before model evaluation, records were allocated to development (n = 246,121), validation (n = 82,040) and locked-test (n = 82,040) partitions in approximately 60:20:20 proportions, stratified by diagnosis and broad product group where feasible. A sensitivity allocation assigned whole PSUs to development (257,295 records; 46 PSUs), validation (80,439 records; 16 PSUs) and test (72,467 records; 15 PSUs) partitions to support evaluation on unseen sampling units; allocation of whole PSUs produced record proportions that departed from 60:20:20.

Two disjoint samples of development cases were used to evaluate the LLM-based systems and were never pooled. A 25-case pilot was coded by all five systems (125 predictions). A 179-case paired sample was coded by the three LLM-based systems (537 predictions); it comprised the first 179 cases, in a fixed order, of a planned 1,000-case development sample; coding stopped before the full list was processed. Conventional baselines were additionally fitted on the full development partition and evaluated on a model-selection subset of the validation partition (49,224 records; 48,263 in the PSU-grouped allocation).

### Coding systems

Five systems were implemented (Fig. 1b). The rules baseline applied ordered diagnosis and anatomical keyword patterns with fallback to permitted unspecified codes and ranked product candidates by text similarity between the narrative and manual product descriptions. The conventional baseline used lowercase unigram and bigram TF-IDF features derived from the narrative, age and sex (sublinear term frequency, minimum document frequency of 3 and at most 50,000 features), with a separate logistic-loss stochastic gradient descent classifier for each task, implemented in scikit-learn. For the pilot, both baselines were trained on 5,000 development records. For the full fits, the TF-IDF classifier was trained on the entire development partition, and the regularization strength was selected from three candidate values on the model-selection subset (1 × 10⁻⁵ was selected for every task in both allocations).

The three LLM-based systems used GPT-6 Luna (OpenAI; model identifier gpt-6-luna) through the OpenAI application programming interface, with reasoning effort set to none and a maximum of 766 output tokens. Each system received the injury narrative, decoded age and sex; the recorded diagnosis, body-part and product fields were withheld. The LLM-alone and RAG systems both received the permitted code dictionary, so their contrast measures the contribution of retrieved manual passages beyond dictionary grounding. The RAG system additionally received the five manual passages most similar to the narrative. The verified RAG system added constrained output (enumerated permitted codes), dictionary validity checks, evidence verification and checks for known rule conflicts, and flagged outputs for review. Each LLM-based system returned a structured output comprising a diagnosis code, a body-part code, up to three ranked product codes, a raw confidence value, supporting narrative spans, manual-passage references (retrieval systems only) and an abstention reason.

### Coding-manual knowledge base and retrieval

The 2025 manual was parsed into 7,277 semantic units, which were assembled into 308 source-linked chunks with a target length of 300–800 tokens. Of these, 276 chunks were within the target range, 29 were shorter and 3 were longer (maximum 1,024 tokens; 175,267 tokens in total). Chunks and narratives were embedded with text-embedding-3-small (OpenAI; 1,536 dimensions), chunk vectors were stored in a Pinecone index, and the five chunks with the highest cosine similarity to each narrative were retrieved. Passage identifiers, source pages, text, hashes and similarity scores were retained.

### Output verification and rule checks

Verification assessed schema validity, the validity of each supplied code against the dictionary, evidence traceability (exact narrative spans and valid manual references) and consistency with cross-field rules from the manual, including mandatory diagnosis–body-part pairings. The mandatory pairing checks were confirmed with 12 synthetic valid and invalid pairs, and the rule checks were audited on all 612 LLM outputs (537 from the paired sample and 75 from the pilot). Exact-span matching was case- and whitespace-sensitive, so changes in letter case or spacing caused a span to fail without implying invented content.

### Endpoints and scoring

For each task, end-to-end accuracy was the proportion of scorable cases with a correct first prediction. Generation failures, invalid first codes and explicit record-level abstentions were scored as incorrect and retained in denominators, and a valid later-ranked alternative was never promoted to the first position. The primary product endpoint was Top-1 agreement with any valid recorded product: the first predicted product was correct if it matched any recorded product code, irrespective of the recorded order, because the manual does not assign meaning to product order. Reordering or duplicating recorded codes does not change this endpoint. Secondary product endpoints were the first recorded product (Product_1) accuracy (the first predicted versus the first recorded product), Top-3 any-product agreement (any of the first three predicted products matched any recorded product) and product-group accuracy based on a crosswalk from exact codes to broad groups. These endpoints measure recovery of one involved product; recovery of the complete recorded product set was not assessed. Joint accuracy required correct diagnosis, body part and Product_1. A task prediction was completed when the output was successful, the system did not abstain on the record and the task code was valid (for products, a valid first product code). Accuracy among completed predictions was calculated on completed cases only and is reported alongside, not instead of, end-to-end accuracy, because completed subsets differ between systems.

### Class-level metrics

Macro-F1 used a fixed label set for each sample and task, comprising the reference labels observed in that sample and common to all systems. Predictions of valid codes outside this set, invalid codes and missing outputs counted as errors for the reference class but did not add classes; their frequencies are reported separately. A full-taxonomy sensitivity analysis averaged F1 over all valid classes, assigning zero to classes without support. We calculated product macro-F1 for the single-label Product_1 task. For the any-product endpoint, we reported whether the first predicted code matched any recorded code. Weighted F1, macro precision and macro recall were secondary measures.

### Statistical analysis

Proportions are reported with Wilson 95% confidence intervals.[32] The comparison was RAG minus the same LLM without retrieval. Paired differences in macro-F1 were estimated with 2,000 paired bootstrap resamples of cases using fixed label sets, with percentile intervals,[33] and tested with 2,000 paired label-swap permutations; P values were adjusted across the three tasks with Holm’s method. [34] Paired differences in accuracy were estimated with bootstrap percentile intervals and tested with exact McNemar’s tests [35] in a separate three-task Holm family. Paired product comparisons used Product_1; paired inference was not performed for the order-invariant endpoint. For individual systems, fixed-label percentile bootstrap intervals for macro-F1 can be shifted downward when a resample omits a rare reference class, which then contributes an F1 of zero. The same mechanism shrinks resampled paired differences toward zero, so percentile intervals for macro-F1 differences, most notably for Product_1, may be displaced toward zero; the permutation tests do not resample cases and are unaffected (Supplementary Methods 2). Analyses were implemented in Python.

### Retrieval diagnostics

Retrieval was evaluated on 24 source-checked fixtures (6 diagnosis, 4 anatomy, 8 product and 6 special-rule queries), each with a pre-identified expected manual passage. For the evaluated configuration, a hit required the expected passage among the top five results, and index rankings were compared with exact cosine search over all chunk embeddings. In offline analyses using saved vectors and no new embedding or index requests, we constructed an entry-level index of 2,845 entries covering all 806 product codes from the native manual PDF and evaluated lexical search over entries and over chunks, and rank fusion of saved vector and lexical rankings. We also evaluated narrative queries and 100 positive controls consisting of literal entry titles. No offline alternative was used for coding.

### Duplicate-narrative audit

Narratives were normalized and exact duplicates were grouped across the full cohort. The audit used partition assignments and narrative text only and did not read locked-test reference outcomes. Duplicate groups shared across partitions did not trigger reallocation.

### Output-length reliability check

After the primary scoring, the 25 pilot cases were re-run for the three LLM-based systems with the output limit raised to 1,536 tokens and with prompts, schemas and saved retrieval passages unchanged. The run was completed in two sessions; the 53 responses from the first session were retained, the request rejected by the provider was not retried, and the remaining 24 requests were sent in the second. Because these cases overlap the pilot, this check assessed technical completion and evidence traceability, not accuracy. A complete coding prediction required valid diagnosis, body-part and product codes, no abstention and a schema-complete output; evidence traceability required exact narrative spans and valid manual references, with an empty reference list permitted only for fully abstained outputs supplying no codes.

## DECLARATIONS

### Ethics approval and consent to participate

This study used publicly available, de-identified NEISS data and did not constitute human subjects research; institutional review board approval and informed consent were not required.

### Consent for publication

Not applicable.

### Availability of data and materials

All data analyzed during this study are available at the National Electronic Injury Surveillance System: https://www.cpsc.gov/Research--Statistics/NEISS-Injury-Data; code and supporting materials are available at: https://github.com/MudassserRasool/neiss-rag-injury-coding.

## Authors’ contributions

JY designed the study and drafted the manuscript. JY and MR performed the data extraction and statistical analysis. All authors contributed to interpretation of the results, critical revision of the manuscript for important intellectual content, and approved the final version for submission.

## Data Availability

All data produced are available online at https://www.cpsc.gov/Research--Statistics/NEISS-Injury-Data

## Acknowledgements

None.

## Supplementary Information

### Supplementary Methods

#### Supplementary Methods 1. Product endpoints and scoring rules

NEISS records up to three product codes per case. The 2025 NEISS Coding Manual does not assign meaning to the order in which multiple products are recorded, so the first recorded product (Product_1) is not a privileged reference in multi-product cases. Product performance was therefore scored with four endpoints, each applied to the same saved outputs.

1. Top-1 agreement with any valid recorded product (primary): the first predicted product code is correct if it equals any valid recorded product code. The endpoint is invariant to the order and to duplication of recorded codes.
2. Product_1 accuracy (secondary): the first predicted product code is correct only if it equals Product_1. This endpoint preserves comparability with the original analysis plan and is the basis of the paired McNemar’s test and of product macro-F1.
3. Top-3 any-product agreement (secondary): correct if any valid code among the first three ranked predictions equals any valid recorded product.
4. Product-group accuracy (secondary): Product_1 and the first predicted product are mapped to broad product groups through a crosswalk from exact codes to groups, and agreement of groups is scored.

The following rules applied to all endpoints. Generation failures, invalid first codes and explicit record-level abstentions were scored as incorrect on every scorable task and retained in denominators. A valid later-ranked alternative was never promoted to the first position. Ranked alternatives were not interpreted as a prediction of the complete set of involved products, and recovery of the complete recorded set was not assessed. Fields supplied alongside an explicit record-level abstention were not credited.

The crosswalk records, for every exact product code, the broad group or groups to which it maps; codes mapping to more than one group and codes without a mapping are retained in the crosswalk audit. All 179 reference Product_1 codes in the paired sample mapped to a unique group, so the grouped denominator remained 179; prediction failures and predicted codes without a unique mapping were scored as incorrect. The broad groups follow a historical grouping, and their equivalence to a fixed 2025 grouping has not been established.

#### Supplementary Methods 2. Macro-F1 label sets and resampling behavior

For a cohort, a task and a fixed label set *L*, macro-F1 is the unweighted mean of class-specific F1 over the classes in *L*:

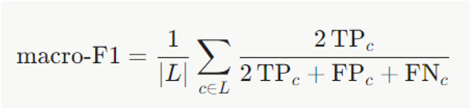

In the primary (observed-reference) analysis, *L* is the set of reference labels observed in the cohort for that task and is common to all systems. A prediction of a valid code outside *L*, an invalid code or a missing output is a false negative for the reference class and does not add a class to *L*. In the full-taxonomy sensitivity analysis, *L* contains every valid class in the taxonomy and classes with a zero denominator receive F1 = 0. Because such classes contribute zero and the F1 values of observed classes are unchanged, the full-taxonomy value equals the observed-reference value multiplied by the proportion of taxonomy classes observed; for Product_1 in the paired sample this factor is 84/806.

Bootstrap resampling with a fixed label set behaves poorly when many reference classes are rare. A class represented by a single case is absent from a resample of *n* cases with probability (1 − 1/*n*)ⁿ, approximately 0.37 for *n* = 179. An absent class remains in *L* with F1 = 0, so resampled macro-F1 values for individual systems are shifted downward, and percentile intervals can lie entirely below the observed estimate; this occurred for Product_1, where 84 classes were observed among 179 cases. These intervals are therefore reported as resampling diagnostics rather than confidence intervals. For paired differences, an absent class contributes zero to both systems, so resampled differences are shrunk toward zero, and percentile intervals for macro-F1 differences can be displaced toward zero. The paired label-swap permutation tests exchange system labels within cases without resampling cases and are not affected by this mechanism. Wilson intervals for proportions are not affected.

## Supplementary Notes

### Supplementary Note 1. Diagnosis code 74 in the 2025 NEISS Coding Manual

The 2025 NEISS Coding Manual used in this study contains conflicting instructions for dermatitis. The diagnosis table (PDF pages 16–17) and Appendix B list dermatitis/conjunctivitis as diagnosis code 74, whereas the paragraph on contact dermatitis (PDF page 20) instructs coders to use code 71, which the diagnosis table defines as other/not stated. The discrepancy is present in the original document.

In the 179-case paired sample, four records received diagnosis code 74 in ten outputs (three LLM-alone, three RAG and four verified RAG outputs); six of these outputs also contained an explicit record-level abstention. These are potentially affected predictions, not errors confirmed to result from the discrepancy. Code 74 was retained as a permitted code, the original predictions and both manual passages were preserved, no replacement code was inferred, and affected outputs were flagged for human review pending authoritative clarification.

### Supplementary Note 2. Details of the output-length reliability check

The check comprised 78 planned requests: three synthetic probes and 75 case outputs (25 pilot cases for each of the three LLM-based systems), all using GPT-6 Luna with a 1,536-token output limit and the original prompts, output schemas and saved retrieval passages. Fresh retrieval and the offline retrieval alternatives were not used. Both unsuccessful outputs were verified RAG outputs and were retained in the 25-case denominators. One verified RAG response repeated part of the output schema and reached the 1,536-token limit before returning a prediction; its cause cannot be established from a single response.

## Supplementary Tables

**Supplementary Table 1.** Additional characteristics of the 2025 NEISS eligible cohort (unweighted)

| **Characteristic** | **Category** | **Value** |
|---|---|---|
| Records | Eligible | 410,201 |
|  | Excluded | 0 |
| Narrative length, characters | Median (Q1–Q3) | 114 (82–163) |
| Age among records with known age, years | Median (Q1–Q3) | 29 (10–63) |
| Primary diagnosis, n (%) | Other/not stated | 101,480 (24.74) |
|  | Fracture | 65,595 (15.99) |
|  | Laceration | 58,450 (14.25) |
|  | Internal organ injury | 52,684 (12.84) |
|  | Contusion/abrasion | 39,034 (9.52) |
|  | Strain/sprain | 30,958 (7.55) |
| Primary body part, n (%) | Head | 81,223 (19.80) |
|  | Face | 35,475 (8.65) |
|  | Lower trunk | 34,370 (8.38) |
|  | Finger | 28,826 (7.03) |
|  | Upper trunk | 24,724 (6.03) |
| Disposition, n (%) | Treated and released | 343,264 (83.68) |
|  | Admitted | 49,942 (12.18) |
|  | Left without being seen | 7,767 (1.89) |
|  | Transferred | 4,573 (1.11) |
|  | Held for observation | 4,261 (1.04) |
|  | Fatality | 376 (0.09) |
|  | Unknown | 18 (<0.01) |
| Broad product group in any product field, n (%) | Home structures | 136,439 (33.26) |
|  | Sports and recreation | 120,491 (29.37) |
|  | Furnishings | 99,341 (24.22) |
|  | Personal items | 25,122 (6.12) |
|  | Housewares | 18,729 (4.57) |

Percentages are unweighted and use 410,201 records as the denominator. The most frequent diagnosis and body-part categories are shown. Product-group categories overlap because a case can involve several products, so their counts must not be summed; groups follow the historical grouping described in Supplementary Methods 1.

**Supplementary Table 2.** Accuracy, macro-F1, completion and accuracy among completed predictions for all tasks.

| **Sample** | **System** | **Task** | **Accuracy (95% CI)** | **Macro-F1 (bootstrap range)** | **Completed, n** | **Completion (95% CI)** | **Accuracy among completed (95% CI)** |
|---|---|---|---|---|---|---|---|
| Paired development (n = 179) | LLM alone | Diagnosis | 0.542 (0.469–0.613) | 0.615 (0.424–0.663) | 118 | 0.659 (0.587–0.725) | 0.822 (0.743–0.881) |
|  |  | Body part | 0.564 (0.491–0.635) | 0.619 (0.470–0.650) | 118 | 0.659 (0.587–0.725) | 0.856 (0.781–0.908) |
|  |  | Product_1 | 0.436 (0.365–0.509) | 0.518 (0.313–0.442) | 113 | 0.631 (0.559–0.699) | 0.690 (0.600–0.768) |
|  | RAG | Diagnosis | 0.609 (0.536–0.677) | 0.672 (0.476–0.719) | 115 | 0.642 (0.570–0.709) | 0.948 (0.891–0.976) |
|  |  | Body part | 0.536 (0.463–0.608) | 0.590 (0.443–0.627) | 115 | 0.642 (0.570–0.709) | 0.835 (0.756–0.892) |
|  |  | Product_1 | 0.385 (0.317–0.458) | 0.456 (0.274–0.395) | 108 | 0.603 (0.530–0.672) | 0.639 (0.545–0.723) |
|  | Verified RAG | Diagnosis | 0.642 (0.570–0.709) | 0.728 (0.544–0.766) | 126 | 0.704 (0.633–0.766) | 0.913 (0.850–0.951) |
|  |  | Body part | 0.592 (0.519–0.661) | 0.688 (0.531–0.713) | 126 | 0.704 (0.633–0.766) | 0.841 (0.768–0.895) |
|  |  | Product_1 | 0.458 (0.387–0.531) | 0.509 (0.310–0.435) | 125 | 0.698 (0.627–0.761) | 0.656 (0.569–0.734) |
| Pilot (n = 25) | Rules | Diagnosis | 0.840 (0.653–0.936) | 0.890 (0.554–0.969) | 22 | 0.880 (0.700–0.958) | 0.955 (0.782–0.992) |
|  |  | Body part | 0.560 (0.371–0.733) | 0.565 (0.244–0.583) | 23 | 0.920 (0.750–0.978) | 0.609 (0.408–0.778) |
|  |  | Product_1 | 0.320 (0.172–0.516) | 0.350 (0.100–0.350) | 13 | 0.520 (0.335–0.700) | 0.615 (0.355–0.823) |
|  | TF-IDF | Diagnosis | 0.960 (0.805–0.993) | 0.957 (0.646–1.000) | 25 | 1.000 (0.867–1.000) | 0.960 (0.805–0.993) |
|  |  | Body part | 0.880 (0.700–0.958) | 0.931 (0.523–0.914) | 25 | 1.000 (0.867–1.000) | 0.880 (0.700–0.958) |
|  |  | Product_1 | 0.680 (0.484–0.828) | 0.545 (0.273–0.525) | 25 | 1.000 (0.867–1.000) | 0.680 (0.484–0.828) |
|  | LLM alone | Diagnosis | 0.680 (0.484–0.828) | 0.769 (0.440–0.833) | 19 | 0.760 (0.566–0.885) | 0.895 (0.686–0.971) |
|  |  | Body part | 0.760 (0.566–0.885) | 0.778 (0.458–0.798) | 19 | 0.760 (0.566–0.885) | 1.000 (0.832–1.000) |
|  |  | Product_1 | 0.520 (0.335–0.700) | 0.540 (0.237–0.500) | 19 | 0.760 (0.566–0.885) | 0.684 (0.460–0.846) |
|  | RAG | Diagnosis | 0.640 (0.445–0.798) | 0.688 (0.403–0.785) | 17 | 0.680 (0.484–0.828) | 0.941 (0.730–0.990) |
|  |  | Body part | 0.640 (0.445–0.798) | 0.772 (0.387–0.783) | 17 | 0.680 (0.484–0.828) | 0.941 (0.730–0.990) |
|  |  | Product_1 | 0.520 (0.335–0.700) | 0.540 (0.237–0.500) | 17 | 0.680 (0.484–0.828) | 0.765 (0.527–0.904) |
|  | Verified RAG | Diagnosis | 0.720 (0.524–0.857) | 0.737 (0.479–0.824) | 18 | 0.720 (0.524–0.857) | 1.000 (0.824–1.000) |
|  |  | Body part | 0.720 (0.524–0.857) | 0.844 (0.447–0.830) | 18 | 0.720 (0.524–0.857) | 1.000 (0.824–1.000) |
|  |  | Product_1 | 0.560 (0.371–0.733) | 0.550 (0.250–0.500) | 18 | 0.720 (0.524–0.857) | 0.778 (0.548–0.910) |

Accuracy and completion use all scorable cases as the denominator; accuracy among completed predictions uses completed cases only. Completion requires a successful output, no record-level abstention and a valid code for the task. Macro-F1 uses the observed-reference label set; product macro-F1 refers to Product\_1 classification. Bootstrap ranges are fixed-label percentile ranges from 2,000 resamples; they are resampling diagnostics rather than confidence intervals and can exclude the point estimate when rare classes are omitted from resamples (Supplementary Methods 2). Accuracy and completion intervals are Wilson 95% confidence intervals.

**Supplementary Table 3.** Secondary class-level metrics in the 179-case paired development sample.

| **System** | **Task** | **Accuracy** | **Macro-F1** | **Weighted F1** | **Macro precision** | **Macro recall** |
|---|---|---|---|---|---|---|
| LLM alone | Diagnosis | 0.542 | 0.615 | 0.594 | 0.766 | 0.587 |
|  | Body part | 0.564 | 0.619 | 0.657 | 0.772 | 0.541 |
|  | Product_1 | 0.436 | 0.518 | 0.472 | 0.571 | 0.516 |
|  | Product group | 0.553 | 0.650 | 0.661 | 0.835 | 0.610 |
| RAG | Diagnosis | 0.609 | 0.672 | 0.723 | 0.854 | 0.587 |
|  | Body part | 0.536 | 0.590 | 0.636 | 0.773 | 0.518 |
|  | Product_1 | 0.385 | 0.456 | 0.402 | 0.488 | 0.468 |
|  | Product group | 0.536 | 0.702 | 0.624 | 0.891 | 0.638 |
| Verified RAG | Diagnosis | 0.642 | 0.728 | 0.724 | 0.828 | 0.688 |
|  | Body part | 0.592 | 0.688 | 0.680 | 0.812 | 0.619 |
|  | Product_1 | 0.458 | 0.509 | 0.479 | 0.545 | 0.524 |
|  | Product group | 0.603 | 0.655 | 0.700 | 0.828 | 0.600 |

Product-group metrics map Product\_1 and the first predicted product to broad product groups (Supplementary Methods 1); all 179 reference codes mapped to a unique group. Failures and abstentions are scored as incorrect.

**Supplementary Table 4.** Product_1 label support and full-taxonomy sensitivity in the 179-case paired development sample.

| **System** | **Observed classes/taxonomy classes** | **Observed-reference macro-F1 (bootstrap range)** | **Full-taxonomy macro-F1 (bootstrap range)** | **Invalid predictions, n** | **Valid predictions outside observed labels, n** | **Missing predictions, n** |
|---|---|---|---|---|---|---|
| LLM alone | 84/806 | 0.518 (0.313–0.442) | 0.054 (0.033–0.046) | 1 | 23 | 65 |
| RAG | 84/806 | 0.456 (0.274–0.395) | 0.048 (0.029–0.041) | 0 | 24 | 71 |
| Verified RAG | 84/806 | 0.509 (0.310–0.435) | 0.053 (0.032–0.045) | 0 | 28 | 54 |

Missing predictions comprise unsuccessful outputs, record-level abstentions and outputs without a first product code; invalid codes are counted separately among otherwise usable outputs. Full-taxonomy macro-F1 assigns F1 = 0 to the 722 classes without support and therefore equals the observed-reference value multiplied by 84/806. Bootstrap ranges are resampling diagnostics, not confidence intervals (Supplementary Methods 2).

**Supplementary Table 5.** Top-1 and Top-3 agreement with any recorded product.

| **Sample** | **System** | **Top-1 correct/N** | **Top-3 correct/N** | **Top-3 agreement (95% CI)** |
|---|---|---|---|---|
| Paired development (n = 179) | LLM alone | 83/179 | 83/179 | 0.464 (0.392–0.537) |
|  | RAG | 72/179 | 73/179 | 0.408 (0.339–0.481) |
|  | Verified RAG | 84/179 | 85/179 | 0.475 (0.403–0.548) |
| Pilot (n = 25) | Rules | 8/25 | 10/25 | 0.400 (0.234–0.593) |
|  | TF-IDF | 17/25 | 20/25 | 0.800 (0.609–0.911) |
|  | LLM alone | 13/25 | 13/25 | 0.520 (0.335–0.700) |
|  | RAG | 13/25 | 13/25 | 0.520 (0.335–0.700) |
|  | Verified RAG | 14/25 | 14/25 | 0.560 (0.371–0.733) |

Top-3 agreement is correct when any valid code among the first three ranked predictions matches any valid recorded product. It measures recovery of one involved product, not of the complete recorded product set. Failed outputs and record-level abstentions are scored as incorrect. Intervals are Wilson 95% confidence intervals.

**Supplementary Table 6.** Age composition, narrative length and record-level abstention in the 179-case paired development sample.

| **Age group, years** | **Cases, n** | **Mean narrative length, characters** | **Abstentions, LLM alone, n (%)** | **Abstentions, RAG, n (%)** | **Abstentions, verified RAG, n (%)** |
|---|---|---|---|---|---|
| <18 | 69 | 123.7 | 9 (13.0) | 12 (17.4) | 14 (20.3) |
| 18–64 | 65 | 131.6 | 18 (27.7) | 21 (32.3) | 11 (16.9) |
| ≥65 | 45 | 144.9 | 29 (64.4) | 28 (62.2) | 24 (53.3) |
| All | 179 | 131.9 | 56 (31.3) | 61 (34.1) | 49 (27.4) |

Narrative length measures available text, not clinical completeness. No case in the sample had unknown age.

**Supplementary Table 7.** End-to-end accuracy by subgroup in the 179-case paired development sample.

| **Subgroup** | **Category** | **Task** | **Cases, n** | **LLM alone** | **RAG** | **Verified RAG** |
|---|---|---|---|---|---|---|
| Age, years | <18 | Diagnosis | 69 | 0.696 (0.579–0.792) | 0.768 (0.656–0.852) | 0.725 (0.610–0.816) |
|  | <18 | Body part | 69 | 0.710 (0.594–0.804) | 0.667 (0.549–0.766) | 0.667 (0.549–0.766) |
|  | <18 | Product_1 | 69 | 0.536 (0.420–0.649) | 0.507 (0.392–0.622) | 0.522 (0.406–0.635) |
|  | 18–64 | Diagnosis | 65 | 0.600 (0.479–0.710) | 0.631 (0.509–0.738) | 0.738 (0.620–0.830) |
|  | 18–64 | Body part | 65 | 0.662 (0.540–0.765) | 0.615 (0.494–0.724) | 0.723 (0.604–0.817) |
|  | 18–64 | Product_1 | 65 | 0.538 (0.419–0.654) | 0.446 (0.332–0.567) | 0.569 (0.448–0.682) |
|  | ≥65 | Diagnosis | 45 | 0.222 (0.125–0.363) | 0.333 (0.214–0.479) | 0.378 (0.251–0.524) |
|  | ≥65 | Body part | 45 | 0.200 (0.109–0.338) | 0.222 (0.125–0.363) | 0.289 (0.177–0.434) |
|  | ≥65 | Product_1 | 45 | 0.133 (0.063–0.262) | 0.111 (0.048–0.235) | 0.200 (0.109–0.338) |
| Diagnosis frequency | Common | Diagnosis | 172 | 0.547 (0.472–0.619) | 0.616 (0.542–0.686) | 0.651 (0.577–0.718) |
|  | Rare | Diagnosis | 7 | 0.429 (0.158–0.750) | 0.429 (0.158–0.750) | 0.429 (0.158–0.750) |
| Exact-product frequency | Common | Product_1 | 93 | 0.366 (0.275–0.467) | 0.290 (0.208–0.389) | 0.409 (0.314–0.510) |
|  | Rare | Product_1 | 86 | 0.512 (0.408–0.614) | 0.488 (0.386–0.592) | 0.512 (0.408–0.614) |
| Product-group frequency | Common | Product_1 | 177 | 0.429 (0.359–0.503) | 0.379 (0.310–0.452) | 0.458 (0.386–0.531) |
|  | Rare | Product_1 | 2 | 1.000 (0.342–1.000) | 1.000 (0.342–1.000) | 0.500 (0.095–0.905) |

Values are proportions with Wilson 95% confidence intervals; all scorable cases in each subgroup form the denominator, and failures and abstentions are scored as incorrect. Common and rare categories follow frozen definitions derived from development data.

**Supplementary Table 8.** Accuracy among completed predictions by subgroup in the 179-case paired development sample.

| **Subgroup** | **Category** | **Task** | **LLM alone** | **RAG** | **Verified RAG** |
|---|---|---|---|---|---|
| Age, years | <18 | Diagnosis | 0.828 (0.711–0.904); 58 | 0.964 (0.877–0.990); 55 | 0.926 (0.824–0.971); 54 |
|  | <18 | Body part | 0.845 (0.731–0.916); 58 | 0.836 (0.717–0.911); 55 | 0.852 (0.734–0.923); 54 |
|  | <18 | Product_1 | 0.649 (0.519–0.760); 57 | 0.660 (0.526–0.773); 53 | 0.667 (0.534–0.778); 54 |
|  | 18–64 | Diagnosis | 0.848 (0.718–0.924); 46 | 0.953 (0.845–0.987); 43 | 0.906 (0.797–0.959); 53 |
|  | 18–64 | Body part | 0.935 (0.825–0.978); 46 | 0.930 (0.814–0.976); 43 | 0.887 (0.774–0.947); 53 |
|  | 18–64 | Product_1 | 0.814 (0.674–0.903); 43 | 0.690 (0.540–0.809); 42 | 0.698 (0.565–0.805); 53 |
|  | ≥65 | Diagnosis | 0.714 (0.454–0.883); 14 | 0.882 (0.657–0.967); 17 | 0.895 (0.686–0.971); 19 |
|  | ≥65 | Body part | 0.643 (0.388–0.837); 14 | 0.588 (0.360–0.784); 17 | 0.684 (0.460–0.846); 19 |
|  | ≥65 | Product_1 | 0.462 (0.232–0.709); 13 | 0.385 (0.177–0.645); 13 | 0.500 (0.290–0.710); 18 |
| Diagnosis frequency | Common | Diagnosis | 0.817 (0.737–0.877); 115 | 0.955 (0.899–0.981); 111 | 0.926 (0.865–0.960); 121 |
|  | Rare | Diagnosis | 1.000 (0.439–1.000); 3 | 0.750 (0.301–0.954); 4 | 0.600 (0.231–0.882); 5 |
| Exact-product frequency | Common | Product_1 | 0.739 (0.597–0.844); 46 | 0.628 (0.479–0.756); 43 | 0.633 (0.507–0.744); 60 |
|  | Rare | Product_1 | 0.657 (0.537–0.759); 67 | 0.646 (0.525–0.751); 65 | 0.677 (0.556–0.778); 65 |
| Product-group frequency | Common | Product_1 | 0.685 (0.593–0.764); 111 | 0.632 (0.537–0.718); 106 | 0.653 (0.566–0.731); 124 |
|  | Rare | Product_1 | 1.000 (0.342–1.000); 2 | 1.000 (0.342–1.000); 2 | 1.000 (0.207–1.000); 1 |

Each cell gives accuracy (Wilson 95% CI) followed by the number of completed predictions, which forms the denominator. Completed subsets differ between systems, so values are not paired comparisons and must be read together with end-to-end accuracy (Supplementary Table 7).

**Supplementary Table 9.** Conventional baselines fitted on the full development partition.

| **Allocation** | **System** | **Task** | **Model-selection records, n** | **Accuracy (95% CI)** | **Macro-F1** |
|---|---|---|---|---|---|
| Record-level | Rules | Diagnosis | 49,224 | 0.706 (0.701–0.710) | 0.503 |
|  | Rules | Body part | 49,224 | 0.605 (0.601–0.609) | 0.580 |
|  | Rules | Product_1 | 49,224 | 0.332 (0.327–0.336) | 0.313 |
|  | TF-IDF | Diagnosis | 49,224 | 0.940 (0.938–0.942) | 0.815 |
|  | TF-IDF | Body part | 49,224 | 0.915 (0.913–0.918) | 0.870 |
|  | TF-IDF | Product_1 | 49,224 | 0.845 (0.842–0.848) | 0.317 |
| PSU-grouped | Rules | Diagnosis | 48,263 | 0.666 (0.661–0.670) | 0.485 |
|  | Rules | Body part | 48,263 | 0.572 (0.568–0.576) | 0.568 |
|  | Rules | Product_1 | 48,263 | 0.318 (0.314–0.322) | 0.309 |
|  | TF-IDF | Diagnosis | 48,263 | 0.924 (0.921–0.926) | 0.783 |
|  | TF-IDF | Body part | 48,263 | 0.880 (0.877–0.883) | 0.874 |
|  | TF-IDF | Product_1 | 48,263 | 0.835 (0.832–0.839) | 0.311 |

Models were trained on 246,121 (record-level) or 257,295 (PSU-grouped) development records. Wilson intervals were reconstructed from the saved aggregate accuracy and number of records. Macro-F1 retains each model’s original label policy; its interval and class-level errors cannot be reconstructed from aggregate metrics. These model-selection cohorts differ from the LLM evaluation samples.

**Supplementary Table 10.** Technical completion in the output-length reliability check (25 pilot cases, 1,536-token output limit)

| **System** | **Schema-complete outputs** | **Complete coding predictions** | **Evidence traceable** |
|---|---|---|---|
| LLM alone | 25/25; 1.000 (0.867–1.000) | 19/25; 0.760 (0.566–0.885) | 16/25; 0.640 (0.445–0.798) |
| RAG | 25/25; 1.000 (0.867–1.000) | 14/25; 0.560 (0.371–0.733) | 18/25; 0.720 (0.524–0.857) |
| Verified RAG | 23/25; 0.920 (0.750–0.978) | 13/25; 0.520 (0.335–0.700) | 17/25; 0.680 (0.484–0.828) |

Each cell gives count/N, proportion and Wilson 95% confidence interval. A complete coding prediction requires valid diagnosis, body-part and product codes, no record-level abstention and a schema-complete output; it is not an accuracy measure. Evidence traceability requires exact narrative spans and valid manual references, with an empty reference list permitted only for fully abstained outputs supplying no codes; it does not establish semantic correctness. The cases overlap the original pilot and do not form an independent sample.

## REFERENCES

1. Schroeder, T. and K. Ault, The NEISS sample (design and implementation) from 1979 to 1996. Washington, DC: US Consumer Product Safety Commission, 2001.

2. Commission, U.C.P.S., National Electronic Injury Surveillance System All Injury Program, 2025. 2026.

3. Navon, L., et al., Two decades of nonfatal injury data: A scoping review of the National Electronic Injury Surveillance System-All Injury Program, 2001–2021. Injury epidemiology, 2023. 10(1): p. 44.

4. Ye, J., et al., Development and Application of Natural Language Processing on Unstructured Data in Hypertension: A Scoping Review. medRxiv, 2024: p. 2024.02. 27.24303468.

5. Marucci-Wellman, H.R., M.R. Lehto, and H.L. Corns, A practical tool for public health surveillance: Semi-automated coding of short injury narratives from large administrative databases using Naïve Bayes algorithms. Accid Anal Prev, 2015. 84(November): p. 165–176.

6. Bertke, S.J., et al., Development and evaluation of a Naïve Bayesian model for coding causation of workers’ compensation claims. Journal of safety research, 2012. 43(5-6): p. 327–332.

7. Omaki, E., et al., Understanding the circumstances of paediatric fall injuries: a machine learning analysis of NEISS narratives. Injury prevention, 2023. 29(5): p. 384–388.

8. Vallmuur, K., Machine learning approaches to analysing textual injury surveillance data: a systematic review. Accident Analysis & Prevention, 2015. 79: p. 41–49.

9. Soroush, A., et al., Large language models are poor medical coders—benchmarking of medical code querying. Nejm Ai, 2024. 1(5): p. AIdbp2300040.

10. Burford, K.G., et al., Use of generative AI to identify helmet status among patients with micromobility-related injuries from unstructured clinical notes. JAMA Network Open, 2024. 7(8): p. e2425981.

11. Kumar, R.S.P. and J. Ye, Temporal Patterns and Association Between FIFA World Cup Tournament Periods and Emergency Department-Treated Injuries. medRxiv, 2026: p. 2026.07. 10.26357721.

12. Lewis, P., et al., Retrieval-augmented generation for knowledge-intensive nlp tasks. Advances in neural information processing systems, 2020. 33: p. 9459–9474.

13. Kwan, K., Large language models are good medical coders, if provided with tools. arXiv preprint arXiv:2407.12849, 2024.

14. Ye, J., Artificial intelligence-generated content (AIGC) in biomedical research, healthcare delivery, and clinical practices: technologies, applications, and regulatory considerations. The Artificial Intelligence Review, 2026. 59(2): p. 86.

15. Xiong, G., et al. Benchmarking retrieval-augmented generation for medicine. in Findings of the Association for Computational Linguistics: ACL 2024. 2024.

16. Ye, J., et al., DeepSeek in Healthcare: A Survey of Capabilities, Risks, and Clinical Applications of Open-Source Large Language Models. arXiv preprint arXiv:2506.01257, 2025.

17. Sokolova, M. and G. Lapalme, A systematic analysis of performance measures for classification tasks. Information processing & management, 2009. 45(4): p. 427–437.

18. Opitz, J. and S. Burst, Macro f1 and macro f1. arXiv preprint arXiv:1911.03347, 2019.

19. Ji, Z., et al., Survey of hallucination in natural language generation. ACM computing surveys, 2023. 55(12): p. 1–38.

20. Ye, J., et al., Predicting mortality in critically ill patients with diabetes using machine learning and clinical notes. BMC Medical Informatics and Decision Making, 2020. 20(11): p. 1–7.

21. Gallifant, J., et al., The TRIPOD-LLM reporting guideline for studies using large language models. Nature medicine, 2025. 31(1): p. 60–69.

22. Liu, N.F., et al., Lost in the middle: How language models use long contexts. Transactions of the association for computational linguistics, 2024. 12: p. 157–173.

23. Guo, C., et al. On calibration of modern neural networks. in International conference on machine learning. 2017. PMLR.

24. Kapoor, S. and A. Narayanan, Leakage and the reproducibility crisis in machine-learning-based science. Patterns, 2023. 4(9).

25. Chen, L., M. Zaharia, and J. Zou, How is ChatGPT’s behavior changing over time? arXiv preprint arXiv:2307.09009, 2023.

26. Sainz, O., et al. NLP evaluation in trouble: On the need to measure LLM data contamination for each benchmark. in Findings of the Association for Computational Linguistics: EMNLP 2023. 2023.

27. Zhang, S., et al., Machine learning-based mortality prediction in critically ill patients with hypertension: comparative analysis, fairness, and interpretability. Frontiers in Artificial Intelligence, 2025. 8: p. 1686378.

28. Wang, X., Z. Ren, and J. Ye, Predicting survival time for critically ill patients with heart failure using conformalized survival analysis. AMIA Summits on Translational Science Proceedings, 2025. 2025: p. 576.

29. Collins, G.S., et al., *TRIPOD+ AI statement: updated guidance for reporting clinical prediction models that use regression or machine learning methods*. bmj, 2024. 385.

30. Benchimol, E.I., et al., The REporting of studies Conducted using Observational Routinely-collected health Data (RECORD) statement. PLoS medicine, 2015. 12(10): p. e1001885.

31. Ye, J., et al., Multimodal data hybrid fusion and natural language processing for clinical prediction models. AMIA Summits on Translational Science Proceedings, 2024. 2024: p. 191.

32. Wilson, E.B., Probable inference, the law of succession, and statistical inference. Journal of the American Statistical Association, 1927. 22(158): p. 209–212.

33. Effron, B. and R.J. Tibshirani,.. Monographs on statistics and applied probability, 1993. 57: p. 436.

34. Holm, S., A simple sequentially rejective multiple test procedure. Scandinavian journal of statistics, 1979: p. 65–70.

35. McNemar, Q., Note on the sampling error of the difference between correlated proportions or percentages. Psychometrika, 1947. 12(2): p. 153–157.

